# AMCNet: An Interpretable Deep Attention Mechanism-Convolutional Neural Network for Automated Bone Fracture Detection Across Multiple Anatomical Regions in X-Ray Images

**DOI:** 10.64898/2026.12.17.26370728

**Authors:** Adesina Yinka Abeeb, A. Femi Alamu, Kamorudeen Amuda, Sodiq Ridwan

## Abstract

Bone fractures are among the musculoskeletal injuries with a high incidence rate globally and require early and accurate diagnosis to prevent the consequences of delay or misdiagnosis. Traditional diagnosis relies heavily on individual professional expertise, which is subjective, prone to human error, and varies among practitioners. Some conventional deep learning models also face challenges with accuracy, interpretability, and trustworthiness. This research developed a Convolutional Neural Network (CNN) model enhanced with an attention mechanism and a transformation refinement layer to improve the accuracy, interpretability, and generalization of bone fracture detection. The proposed model, AMCNet, was trained and tested on the Bone Fracture Multi-Region X-ray Dataset, which contains 10,580 radiographic images of various anatomical regions, including limbs, hips, knees, and lumbar areas. Performance was compared with baseline CNN models using accuracy, precision, recall, and F1-score. AMCNet outperformed the baselines, with an accuracy of 99.41%, precision of 98.76%, recall of 100.00%, and F1-score of 99.37%. On the test set it produced three false positives (a false positive rate of 1.12%) and no false negatives. These results come from a single public dataset and have not been clinically validated. AMCNet is a research prototype and not a diagnostic tool. Future work should test the approach on other datasets and in clinical settings.

## 1. Introduction

Computer Science has remained a fast-growing field especially in the areas of artificial intelligence (AI), machine learning and computer vision. These advances have transformed the way multifaceted issues are tackled in various fields. One of these fields is computer vision, a subdiscipline of AI that involves the ability of computers to process and analyze visual data, and it has been becoming more prominent because of its implementation in various fields such as security, agriculture, transportation, and healthcare Krizhevsky et al. [1]. Convolutional neural networks (CNNs) can be considered one of the strongest advances in computer vision. CNNs can learn the hierarchies of spatial features in an image automatically and adaptively, and thus can be very useful in image classification, object detection and segmentation Bertels et al. [2]. In contrast to classical machine learning techniques, CNNs reduce the necessity to extract features manually and are able to learn directly frompixel values, and thus, detect more complex patterns that would be hard to implement manually Feng et al. [3]. This functionality has seen CNNs being a foundation of most intelligent vision systems used today. The usefulness of CNNs is more evident in healthcare, where image processing is crucial to diagnosis and treatment. One of the most data-intensive fields of healthcare is medical imaging, and radiology, pathology, and oncology are based on correct image interpretation Litjens et al. [4]. In this domain, bone fracture detection is one of the areas of increasing concern because of the frequency of its occurrence in emergency and orthopedic practice Cohen and McInnes [5]. According to the Global Burden of Disease Study, the number of new fractures in the world was approximately 178 million in 2019, which rose by 33 percent compared to 1990 Ballesteros et al. [6]. There are around 455 million people with a fracture who have had an acute or chronic condition, and this has resulted in around 26 million years lived with disability. This trend raises the issue concerning the necessity to find a better way of diagnosis. In a situation whereby a fracture is misdiagnosed, it can result to delay in treatment, affect healing and may also cause complications Tian [7]. The conventional methods professionals used in detecting bone fracture heavily rely on individual professional expertise in analyzing and accurately interpreting the CT or X-ray images. Thus, these methods are subjective, prone to human error and there is likely to be a degree of variation among different practitioners Tian [7]. Recently, CNNs have been used successfully by several researchers to identify fractures in X-rays and Computed Tomography (CT) scans and the models performed at the same level or even better than human experts. For instance, Kuo et al. Wang et al. [8] were able to demonstrate that deep learning models can be used to detect fractures with high specificity and sensitivity and that they can possibly assist radiologists in practice. However, even though CNNs perform well, one of their weaknesses is the inability to provide interpretability, lack of transparency, and difficulty stating which areas of an image contribute most to the model’s predictions Patricio et al. [9]. In clinical practice, this opacity might undermine clinician trust and limit acceptance, especially in diagnostic areas where understanding and accountability are critical Teng et al. [10]. Attention mechanisms provide a solution to this issue. CNN models can integrate modules like the Convolutional Block Attention Module (CBAM), where they can learn to weight important areas or features of interest in an output, such as areas likely to show bone discontinuity during inference Han et al. [11]. These attention maps add both accuracy and interpretability to predictions by highlighting which features in a given image are most salient for each prediction. Several recent studies integrating attention mechanisms into CNNs for fracture detection report enhanced performance and clearer visual explanations Selvaraj et al. [12]; Wang et al. [8]. Health systems such as the NHS have begun to accept AI tools to assist in fracture detection because they have understood that up to one in ten fractures can be missed in an emergency setting. Due to the growing concerns of fractures around the world, combined with demonstrated success of attention enhanced CNNs, this study intended to develop an intelligent vision system that ensures reliable and interpretable bone fracture detection.

## 2. Literature Review

### 2.1 Bone Fracture Detection

Bone fracture refers to a break or crack in a bone, often caused by trauma such as falls, accidents or overuse. Since 1990, the number of fracture cases has risen steadily, reaching about 172.79 million new cases worldwide in 2021 Yan et al. [13]. Accurate diagnosis usually begins with medical imaging, and X-rays remain the most widely used because they are affordable, accessible and effective for visualizing bone structure Endara-Mina et al. [14]. CT scans are preferred when detailed three-dimensional views are required, while MRI is used for detecting stress fractures because of its sensitivity Woldeyesus et al. [15]. However, all these traditional methods of detecting bone fracture are based on visual assessment and interpretation by the professionals. Thus, they heavily rely on individual professional expertise in analyzing and accurately interpreting the images. Some of the disadvantages of these methods is that subtle fractures may be hard to detect or easily overlooked, reducing the accuracy of the diagnosis Alam et al. [16]. These challenges highlight the need for automated tools that assist clinicians in making faster and more accurate fracture assessments. Deep learning has greatly demonstrated itself as having a great potential in detecting fractures with a lot of ease than the human aspect. It also allows more enhanced accuracy and analysis of medical images using a computer program Hussain et al. [17].

### 2.2 Convolutional Neural Networks (CNNs)

Fukushima [18] suggested a hierarchical structure of a multilayered artificial neural network known as the neocognitron. It was applied to handwritten character recognition on Japanese and other pattern recognition problems. CNNs use three-dimensional data and perform well in tasks that are related to image segmentation, classification and detection. It is the basic model of image recognition tasks and mostly comprises of convolutional layer, pooling layer and fully connected layer. CNNs capture image’s spatial structure effectively by using hierarchical feature extraction Wang et al. [19]. The image is usually extracted using a mathematical technique known as a convolution operation. This operation typically combines two signals to generate a new one that reflects the influence of one signal on the other and determines a weighted computation depending on their characteristics Moez et al. [20]. One of the earliest CNN models by LeCun et al. [21] is LeNet-5, which is a classic CNN structure based on the earlier neural network architectures. LeNet-5 is mostly used for handwritten digit recognition and is specifically made for the categorization of 28 × 28 grayscale images Lu and Ke [22]. The CNNs experienced a significant breakthrough when AlexNet was developed in 2012 Zhao et al. [23]. AlexNet used a more complex network leveraging advancements in Graphic Processing Unit (GPU) technology and the availability of a very large volume of datasets such as ImageNet Zhao et al. [23]. AlexNet have 8 layers of trainable neural networks, which include 5 convolutional layers and 3 fully connected layers Rangel et al. [24]. It used deeper architectures, which allows for learning more complex patterns from data compared to predecessors that used a smaller network with few layers. ResNet has also led to residual connections that solved the vanishing gradient issue, which enabled the creation of extremely deep and precise networks Wu et al. [25]. The main concept of ResNet is residual learning, such that the network can learn the difference between the input and the output instead of learning to produce the output by itself in the case of shortcut connections or skip connections Li and Papyan [26]. Medical imaging derived several benefits from the architectural innovations of ResNet. The residual connections ensure that the network can learn identity mappings, which makes gradient flow through a very deep network without being degraded Li and Huang [27].

### 2.3 Attention Mechanisms

Although architectures such as the AlexNet and ResNet have brought about a significant advancement in deep learning, there are still some serious challenges, especially in cases of detecting subtle abnormalities. Oftentimes, deep learning models are used to extract large numbers of features, many of which can be redundant or irrelevant. The redundancy and irrelevance often affect the interpretability of the model and diagnostic accuracy Bohmrah and Kaur [28]. In deep learning, attention usually assigns different weights to features or spatial regions, to ensure that the model is emphasizing on the most task-relevant patterns UrRehman et al. [29]. This capability of the attention mechanisms is useful to enhance the visibility of subtle features that might be ignored by the CNNs UrRehman et al. [29]. According to Guo et al. [30], attention mechanisms may be formulated as:

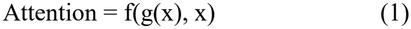

Where: g(x) is a kind of generated attention f(g(x), x) is a processing input vector x based on the attention g(x) which is consistent with processing critical regions and getting information. In general, attention mechanisms can be divided into two main categories: non-Transformer attention mechanisms and Transformer attention mechanisms Xie et al. [31]. The non-Transformer attention mechanisms are attention modules that were developed before, or independently of, the Transformer Xie et al. [31]. While self-attention in Transformers encompasses a relationship across every feature or pixel, these attention mechanisms are typically lightweight, add-ons to convolutional networks or recurrent networks, and help networks weigh the most informative representations, while diminishing non-informative, redundant features Shah and Tembhurne [32]. The CNNs is improved by the non-Transformer attention through the enhancement of local feature focus but CNNs is enhanced by Transformer-based attentions through the introduction of a global self-attention which allows the models to identify and capture a long-range dependency across the density of the whole image Chibuike and Yang [33].

This capacity in particular is useful in medical imaging tasks because interpretations of subtle abnormalities usually depend on the surrounding anatomical context.

### 2.4 Convolutional Block Attention Module (CBAM)

The Convolutional Block Attention Module (CBAM) was developed by Woo et al. [34]. CBAM is both lightweight and generalizable as an attention mechanism which is easily integrated into existing CNN architectures at very little computational cost, especially when measuring against the standard self-attention mechanism used in Transformer-based CNN architectures Yin et al. [35]. The most notable element of CBAM is how the mechanism is employed; channel attention and spatial attention are terminated in order of application to the feature maps. This characteristic of CBAM allows the model to enhance and refine features along the channel (depth of feature map dimensions) without adding any substantive computational overhead, via strong performances of both the channel attention and spatial attention Woo et al. [34].

### 2.5 Improving Bone Fracture Detection Using CNNs with Attention Mechanism

The use of CNNs provide solution to several challenges in bone fracture detection such as heavy reliance on expertise, time-consuming, delay, accuracy concern etc. as identified earlier. CNNs have the capability to capture subtle variations that traditional feature-based methods may not capture and they have the ability to also extract features automatically which makes them have a greater chance to accurately detect complex fracture.

Although, CNNs are powerful to extract features in bone fracture images but they sometimes struggle to lay emphasis on the most relevant region in the image. The integration of attention mechanism into the CNN architecture can be used to overcome this limitation. The attention mechanism provides a guidance to the CNN model to be able to focus on the important areas within the bone fracture image. This makes the detection by the model to be more precise and reliable.

### 2.6 Interpretability in Medical Imaging

The additional advantage of attention mechanisms apart from their performance, is interpretability. Attention mechanisms provide visual attention maps that indicate the regions which are most influential in the prediction made by the model [36]. This has proven to be highly useful in enhancing deep learning models’ interpretability and gives clinicians the opportunity to see whether the process of making a decision is in accordance with an established medical reasoning [37]. Existing studies have shown the level of effectiveness of attention mechanisms in terms of interpretability. Rao and Aalami [38], in a study aiming to improve the visual explainability of AI in clinical setting, reported that saliency heatmaps generated via attention improve transparency and also support clinicians to align the output of AI with diagnostic workflows, which increases trust.

### 2.7 Review of Related Empirical Studies

Jia et al. [39] developed a fully automatic fracture detection model which is based on a deep CNN. The study shows that the attention mechanism improves the detection of small fractures. However, the study is based on one anatomical region (sternum). Sternum fractures have a specific characteristic; therefore, the performance level across other regions that have different shapes, background clutter and thickness cannot be ascertained. The study also does not explore a downstream refinement stage to further align detected features before classification is done.

Wu et al. [40] built a multiple rib fracture detection model using CNN, based on multi-center and quality-normalised chest radiographs. YOLOv3 was adopted to build the detection model. The model sensitivity in the training and testing was 92% and 91.1 with the precision of 68% and 81.6 respectively. The findings showed that the model can be useful in reducing misdiagnosis and workload on radiologists. However, the absence of attention or refinement in the model makes localization weaker and limits interpretability. This lack of attention gives room for improvement.

Wang et al. [41] used a curated dataset of radiographic images to identify ankle fractures using an adapted ResNet-50 with Squeeze-and-Excitation (SE) capability. Comparing the model with others, it was found that the adapted ResNet-50 with SE has a consistently better performance than the other models, with a reported accuracy of 93%, AUC of 95% and recall of 92%. One weakness, however, is that the dataset is narrow in anatomical scope, ankle only, which limits generalizability.

Tahir et al. [42] proposed an ensemble model designed for fracture detection in X-ray images. Multiple CNN architecture was integrated, including MobileNetV2, InceptionV3, VGG16, and ResNet50. The ensemble approach achieved an accuracy of 92.96%, which shows the benefits of model fusion in improving fracture detection. However, ensemble model increases computational complexity.

Chien et al. [43], in an attempt to design improved models and train the models on GRAZPEDWRI-DX dataset (pediatric wrist fracture), YOLOv8-AM was proposed, incorporating four different attention modules, including CBAM, Global Attention Mechanism (GAM), Efficient Channel Attention (ECA), and Shuffle Attention (SA). From the result, YOLOv8 + ResBlock + CBAM was found to achieve a mAP 50 of 65.8% compared to 63.6% which is the baseline. This study is in support of the view that a combination of attention types can be helpful. However, computation and implementation complexity can be increased when stacking multiple attention types without a clear ablation showing which of the modules actually contributed the most.

## 3. Material and Methods

### 3.1 Data

This study used dataset on Bone Fracture Multi-Region X-Ray which contains 10,580 radiographic images of various anatomical regions including limbs, hips, knees, and lumbar areas. The dataset was divided into three including training, validation, and test sets. The training, validation and test sets had 9,246, 828 and 506 images correspondingly. To minimize data leakage, images from the same patient were assigned to only one partition. The class distribution was also maintained across the three sets, while duplicate and near-duplicate images was checked to avoid overlap. Data augmentation was applied only to the training set, leaving the validation and test sets unchanged for independent model evaluation.

### 3.2 Data Preprocessing

Images were preprocessed to ensure the neural network reliably learned features. The pipeline applied deterministic, logged operations to allow exact experiment reproduction.

#### 3.2.1 Data Augmentation

Real-time augmentation was applied during training to increase dataset size and enhance model generalization Shorten and Khoshgoftaar [44]. Small rotations (±10–15°), scaling, translations, and horizontal flips were applied when label interpretation was independent of laterality. Brightness and contrast adjustments simulated exposure variation across scanners without creating fracture-like patterns. Augmentation was performed only on the training set to avoid biasing model estimation.

#### 3.2.2 Contrast Limited Adaptive Histogram Equalization (CLAHE)

CLAHE improved local contrast and emphasized faint fracture lines in underexposed areas Zuiderveld [45]. Conservative parameters (clip limit ≈2.0, tile grid 8×8) enhanced local contrast without introducing artifacts. CLAHE was applied uniformly to ensure consistent network inputs.

#### 3.2.3 Normalization

Pixel intensities were normalized after contrast enhancement to stabilize training. For models initialized with ImageNet weights, images were scaled to the ImageNet mean and standard deviation; otherwise, they were scaled to [0,1]. Normalization reduced covariate shift and improved optimizer behavior.

#### 3.2.4 Channel Expansion

Since most radiographs are single-channel grayscale but ResNet-50 expects three channels, grayscale images were expanded via channel replication or mapping. Expanded channels were normalized to ImageNet statistics when using transfer learning, enabling the reuse of pretrained filters.

### 3.3 Feature Extraction (ResNet-50)

ResNet-50 computed hierarchical feature representations He et al. [46]. Early layers encoded low-level structures like edges and bone contours, while deeper layers captured higher-level patterns. In transfer learning, lower layers were initially frozen to retain general visual representations, then deeper layers were fine-tuned to learn radiographic features. Selected feature maps were forwarded to attention and refinement modules.

### 3.4 Attention (CBAM)

CBAM provided channel and spatial attention Woo et al. [34], training multiplicative masks to reweight channel responses and spatial locations, enhancing clinically relevant activations. Attention maps were retained for interpretability and applied to downstream features to focus the classifier on likely fracture regions.

### 3.5 Feature Refinement (Transformation Refinement)

The transformation refinement layer received the attention-weighted feature maps generated by CBAM and further refined their representations before classification. It employed a trainable transformation function to correct potential feature misalignment arising from anatomical variations, X-ray projections and preprocessing effects. The operation was expressed as:

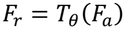

Where:

*F*_*a*_ represented the attention-weighted feature maps produced by CBAM;

*T*_*θ*_ denoted the trainable transformation function parameterized by *θ*;

*F*_*r*_ represented the refined feature maps.

Through this operation, relevant fracture-related features were enhanced while less informative activations were suppressed. The refined feature maps were subsequently passed through global average pooling and fully connected layers to generate predictions for the fractured and non-fractured classes. This refinement stage enabled AMCNet to produce more discriminative feature representations for classification and subsequent interpretability analysis.

### 3.6 Classification

Refined features were transformed into probabilistic predictions and visual outputs.

#### 3.6.1 FC Layer

Pooled feature vectors were fed into fully connected layers, producing logits. Dropout and batch normalization reduced overfitting.

#### 3.6.2 Softmax

Logits were converted to class probabilities via Softmax over two units, easing threshold selection and probability comparison.

#### 3.6.3 Fracture/No Fracture

Final labels were assigned based on the higher Softmax probability. Thresholds other than 0.5 were explored to balance sensitivity and specificity.

#### 3.6.4 Overlay Prediction

Probability maps were overlaid onto original images to guide clinicians, showing predicted fracture regions alongside final labels.

#### 3.6.5 Heatmap

Grad-CAM and CBAM attention maps were converted to heatmaps to visualize decision regions. Representative cases were reviewed with clinicians to verify clinical plausibility.

### 3.7 Monitoring

#### 3.7.1 Performance Monitoring

Training and validation metrics were monitored per epoch, including loss, accuracy, precision, recall, specificity, F1-score, and confusion matrices. Positive and negative predictive values were assessed clinically.

#### 3.7.2 Explainability Tools

Grad-CAM++ heatmaps visualized areas most relied on by the model. Overlays allowed intuitive study of model decisions and revealed alignment with anatomical structures or confounding artifacts.

#### 3.7.3 Implementation Details

The pipeline was implemented in Python 3.12.3 using TensorFlow 2.0 and Keras. Custom CBAM and transformer layers were included. Hardware leveraged NVIDIA Quadro M2200. NumPy and Pandas handled data, Matplotlib and Seaborn for graphics, and Scikit-learn for metrics.

## 4. Results

The performance metrics indicate that the model depicts very good and consistent classification capability of both fractured and non-fractured cases. The model has a precision of 98.76% in the case of fractured class, and this implies that nearly all the images classified as fractured were actually fractured. It also has a perfect recall (100%), which implies that the model was able to recognize all the real cases of fractures without missing any. The F1-score was 99.37%, which indicates an excellent balance between precision and recall. The outcome is similarly strong in the case of the non-fractured category. The model had a precision of 100%, which implies the absence of false positives, and recall of 98.88%, which implies that only few cases were misclassified. The F1-score was 99.44% as well, which confirm robust performance of the model. In general, the accuracy of the model was 99.41% in 506 test samples, that is, it identified 503 of all the images correctly. The macro-average precision, recall and F1-score were 99.38%, 99.44% and 99.41% respectively, while, the corresponding weighted-average values were 99.41%, 99.41% and 99.41% which indicates that performance was stable across both category and not biased to the higher frequency category.

The training and validation accuracy across 20 epochs is shown in Figure 3. The model was able to converge quickly and steadily achieving an ultimate training accuracy of 99.97%. The fact that the training and validation curve are almost parallel indicates that the model has been trained upon useful fracture-related characteristics without overtraining. This stability means that there is a proper combination of attention mechanisms and refinement layer in feature extraction and classification. Furthermore, the comparative results in Table 2 indicate that AMCNet outperformed the baseline models across all evaluated metrics, suggesting the effectiveness of the proposed architecture in improving fracture classification performance.

**Table 1.** Performance Assessment Metrics.

|  | Precision (%) | Recall (%) | F1-score (%) | Support (%) |
|---|---|---|---|---|
| Fractured | 98.76 | 100.00 | 99.37 | 238 |
| Not fractured | 100.00 | 98.88 | 99.44 | 268 |
| Accuracy |  |  | 99.41 | 506 |
| Macro avg | 99.38 | 99.44 | 99.41 | 506 |
| Weighted avg | 99.41 | 99.41 | 99.41 | 506 |

**Table 2.** Ablation and Baseline Comparison.

| Model | Accuracy (%) | Precision (%) | Recall (%) | F1-score (%) |
|---|---|---|---|---|
| ResNet-50 | 65.02 | 59.03 | 67.00 | 64.00 |
| ResNet-50 CBAM | 83.50 | 82.00 | 84.00 | 83.00 |
| AlexNet | 95.65 | 94.99 | 95.89 | 94.97 |
| VGG-16 | 93.12 | 87.00 | 95.00 | 91.01 |
| YOLOv3 | 85.10 | 75.90 | 93.20 | 83.66 |
| **AMCNet (proposed)** | **99.41** | **98.76** | **100.00** | **99.37** |

**Table 3.**
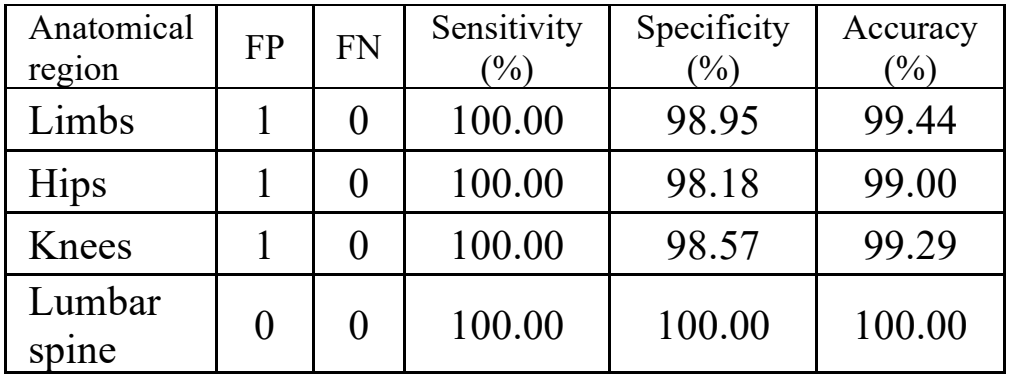
Region-Stratified Test-Set Performance.

| Anatomical region | FP | FN | Sensitivity (%) | Specificity (%) | Accuracy (%) |
|---|---|---|---|---|---|
| Limbs | 1 | 0 | 100.00 | 98.95 | 99.44 |
| Hips | 1 | 0 | 100.00 | 98.18 | 99.00 |
| Knees | 1 | 0 | 100.00 | 98.57 | 99.29 |
| Lumbar spine | 0 | 0 | 100.00 | 100.00 | 100.00 |

**Figure 1.**
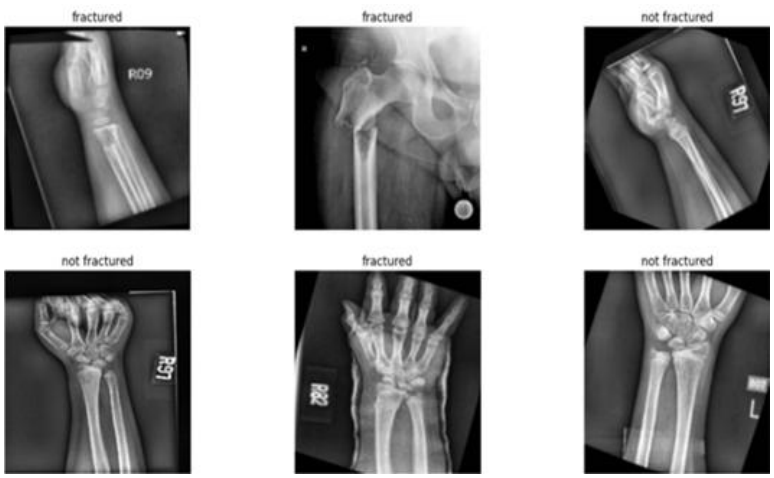
Sample Image from Bone Fracture Multi-Region X-ray Dataset

**Figure 2.**
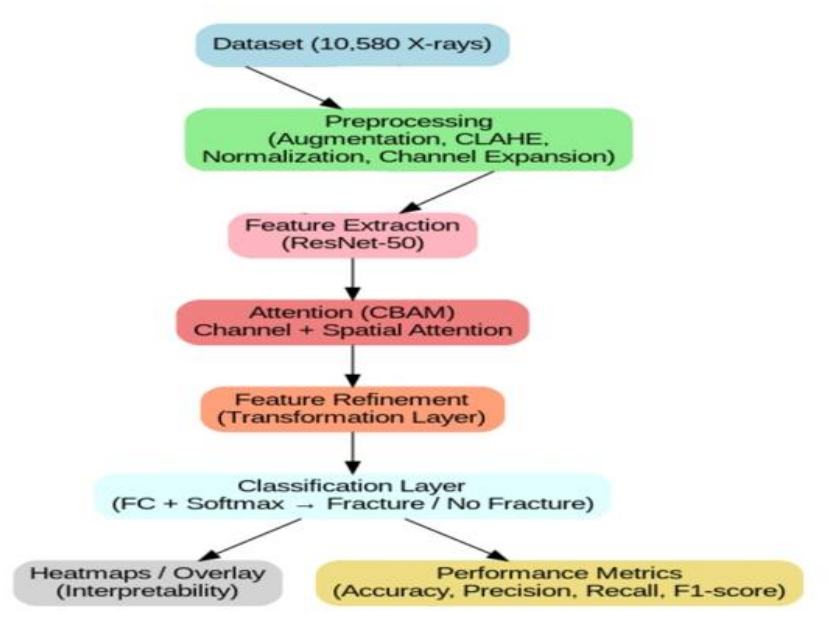
Architecture of the proposed fracture detection model

**Figure 3.**
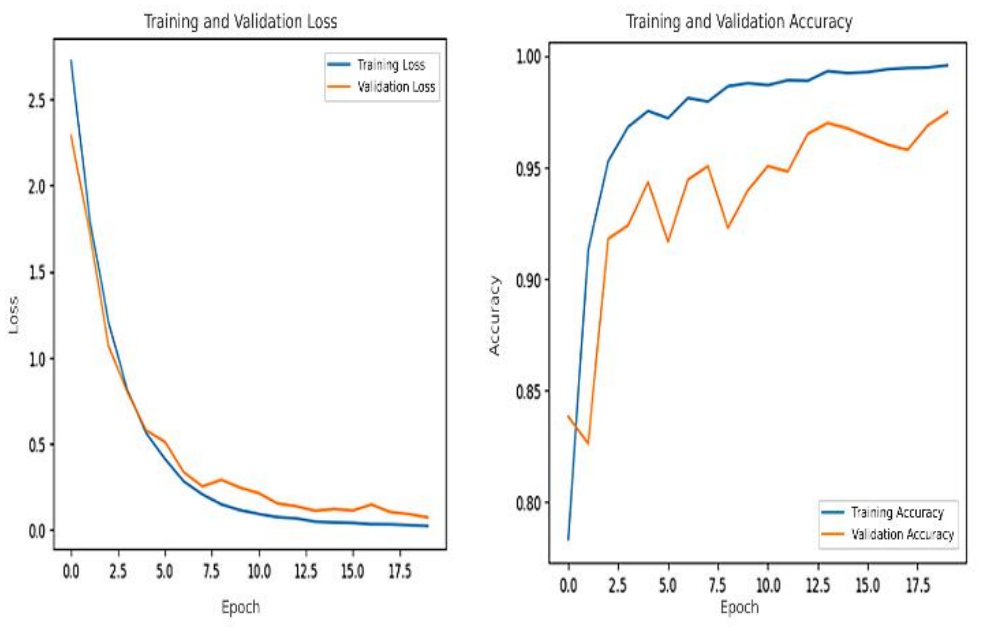
Training and validation performance of AMCNet across 20 epochs, showing changes in model loss and classification accuracy during the training process.

Figure 4 shows the confusion matrix that gives a detailed breakdown of the outcomes of the classification. The model correctly classified 238 fractured cases (true positives) and 265 non-fractured cases (true negatives). There were three false positives with no false negatives being recorded.

**Figure 4.**
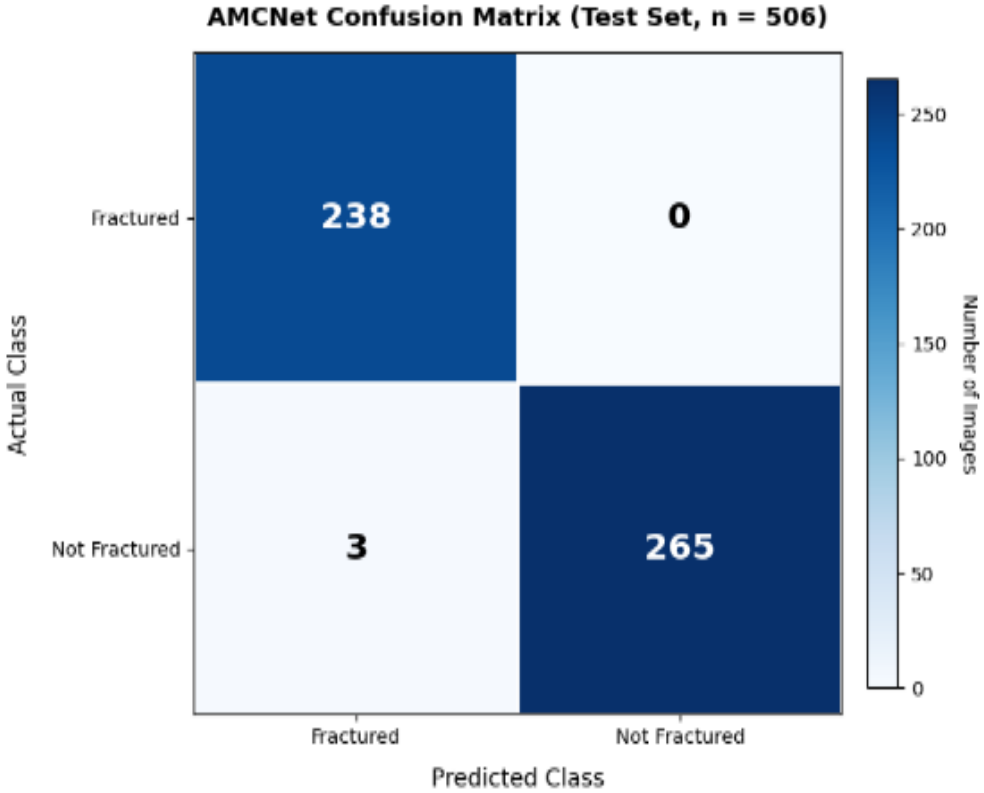
Confusion matrix showing the classification performance of AMCNet on the 506 test images, with 238 true positives, 265 true negatives, 3 false positives and no false negatives

Figure 5 presents Grad-CAM++ for visual explanations of the predictions to have a better understanding of the decision patterns of the model. It is observed that the model accurately highlighted subtle fracture regions. This revealed the model’s ability to attend to fine structural details that may be difficult to detect visually.

**Figure 5.**
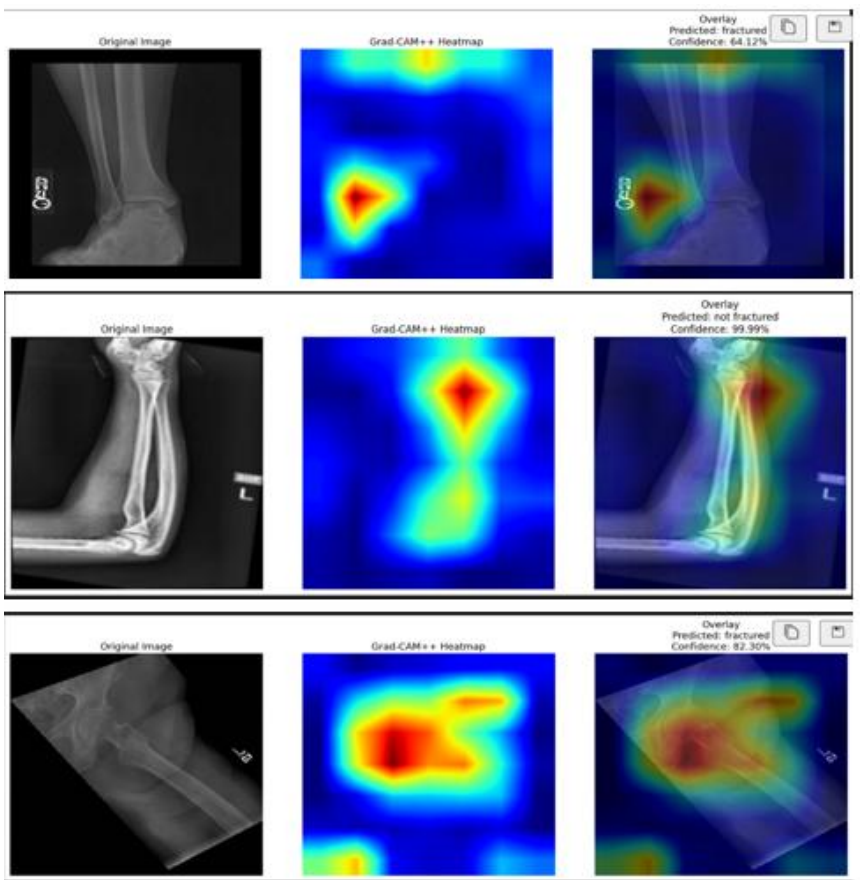
Grad CAM Heatmap

The region-stratified results show that AMCNet achieved 100.00% sensitivity across all four anatomical regions, with no false-negative cases. Specificity ranged from 98.18% to 100.00%. The three false-positive cases occurred in the limbs, hips and knees, with one case in each region. No false positives were recorded for the lumbar spine. These results indicate consistently high classification performance across the anatomical regions.

## 5. Conclusion

This research work proposed a deep learning model in which attention mechanism and a transformation refinement layer were integrated into a CNN model to improve bone fracture detection from medical images. The model was proposed to proffer solution to some challenges faced by traditional diagnostic methods and conventional deep learning models such as level of accuracy, interpretability and clinical trustworthiness. The performance of the proposed model was determined by several metrics such as testing accuracy, training accuracy, recall and F1-score and compared with the performance of other models. The proposed model was however found to work better as compared to some other existing models. The confusion matrix of the proposed model showed that there were no false negatives and only 3 false positives, meaning that the model detected all true fractures in this test set, with a few false positive detections. The proposed model improved the accuracy of bone fracture detection on this dataset and reduced critical errors. It also provides a solution to the issue of interpretability which is often noted as a reason several deep learning models are sluggishly being adopted. In conclusion, this research work reveals that attention augmented deep learning models have potential in medical imaging. These results come from a single public dataset and have not been clinically validated. AMCNet is a research prototype and not a diagnostic tool. Further testing on other datasets and in clinical settings is needed first.

## Data Availability

This study used the publicly available Bone Fracture Multi-Region X-ray Dataset (10,580 radiographic images), available online at https://www.kaggle.com/datasets/bmadushanirodrigo/fracture-multi-region-x-ray-data/data. No new patient data were collected. All results produced in this study are contained in the manuscript.

## Notes

### Competing Interest Statement

The authors have declared no competing interest.

### Author Declarations

The study used ONLY openly available human data. The source data, the Bone Fracture Multi-Region X-ray Dataset (10,580 radiographic images), were publicly available on Kaggle before the study began and can be downloaded at https://www.kaggle.com/datasets/bmadushanirodrigo/fracture-multi-region-x-ray-data/data (a free Kaggle account is needed to download). The dataset is released under the Open Data Commons Attribution License. No new patient data were collected.

## References

[1] A. Krizhevsky, I. Sutskever, and G. E. Hinton, “Imagenet classification with deep convolutional neural networks,” in Advances in Neural Information Processing Systems, vol. 25, 2012.

[2] J. Bertels et al., “Deep learning for medical image analysis: a review,” Medical Image Analysis, 2022.

[3] X. Feng et al., “Deep learning approaches for image classification: a review,” IEEE Access, 2023.

[4] G. Litjens, T. Kooi, B. Bejnordi, A. Setio, F. Ciompi, M. Ghafoorian, J. van der Laak, B. van Ginneken, and C. I. Sanchez, “A survey on deep learning in medical image analysis,” Medical Image Analysis, vol. 42, pp. 60–88, 2017.

[5] J. P. Cohen and M. D. F. McInnes, “Artificial intelligence and fracture detection in orthopedic imaging,” Radiology, 2022.

[6] M. F. Ballesteros et al., “Global burden of fractures and musculoskeletal injuries,” The Lancet Rheumatology, 2021.

[7] Y. Tian, “Artificial intelligence for bone fracture detection in medical imaging,” Journal of Medical Imaging, 2024.

[8] S. Wang et al., “Deep learning models for automated bone fracture detection,” Medical Physics, 2022.

[9] C. Patricio et al., “Explainable deep learning methods in medical imaging,” Artificial Intelligence in Medicine, 2023.

[10] Y. Teng et al., “Trustworthy artificial intelligence in clinical decision support systems,” IEEE Journal of Biomedical and Health Informatics, 2024.

[11] C. S. Han, S. W. Jeong, H. W. Kim, S. M. Choi, and K. M. Lee, “Interpretable multi-label classification for tibiofibula fracture 2d ct images with selective attention and data augmentation,” Diagnostics, vol. 14, no. 23, p. 2740, 2024.

[12] A. Selvaraj et al., “Attention based deep learning models for fracture detection,” Computers in Biology and Medicine, 2025.

[13] J. Yan, F. Li, J. Zhou, Y. Ding, Q. Qin, and C. Jin, “The global burden of fractures and its underlying etiologies: results from and further analysis of the global burden of disease study 2021,” Archives of Osteoporosis, vol. 20, no. 1, pp. 1–13, 2025.

[14] J. Endara-Mina, H. Kumar, B. Ghosh, A. Mehta, R. C. Dey, P. Singh, and J. Quinonez, “Comparative use of ultrasound and radiography for the detection of fractures: a systematic review and narrative synthesis,” Annals of Medicine and Surgery, vol. 85, no. 10, pp. 5085–5095, 2023.

[15] T. A. Woldeyesus, J. E. Gjertsen, I. Dalen, T. Meling, M. Behzadi, K. Harboe, and A. Djuv, “Preoperative ct improves the assessment of stability in trochanteric hip fractures,” Bone and Joint Open, vol. 5, no. 6, pp. 524–531, 2024.

[16] A. Alam, A. S. Al-Shamayleh, N. Thalji, A. Raza, E. A. Morales Barajas, E. B. Thompson, I. de la Torre Diez, and I. Ashraf, “Novel transfer learning based bone fracture detection using radiographic images,” BMC Medical Imaging, vol. 25, no. 1, p. 5, 2025.

[17] S. Hussain et al., “Deep learning approaches for automated bone fracture detection in medical imaging,” Computers in Biology and Medicine, 2023.

[18] K. Fukushima, “Neocognitron: A self-organizing neural network model for a mechanism of pattern recognition unaffected by shift in position,” Biological Cybernetics, vol. 36, no. 4, pp. 193–202, 1980.

[19] Y. Wang et al., “Recent advances in convolutional neural networks for image recognition,” IEEE Transactions on Neural Networks and Learning Systems, 2025.

[20] A. Moez et al., “Mathematical foundations of convolution operations in deep learning,” Neural Computing and Applications, 2023.

[21] Y. LeCun et al., “Backpropagation applied to handwritten zip code recognition,” Neural Computation, vol. 1, no. 4, pp. 541–551, 1989.

[22] Y. Lu and Q. Ke, “Deep convolutional networks for handwritten digit recognition,” Pattern Recognition Letters, 2024.

[23] H. Zhao et al., “Advances in deep convolutional neural networks for visual recognition,” IEEE Access, 2024.

[24] J. Rangel et al., “Analysis of deep cnn architectures for image classification tasks,” Computer Vision and Image Understanding, 2024.

[25] Z. Wu et al., “Residual learning frameworks for deep neural networks in image recognition,” IEEE Transactions on Pattern Analysis and Machine Intelligence, 2025.

[26] Z. Li and V. Papyan, “Residual learning and gradient flow in deep neural networks,” Journal of Machine Learning Research, 2023.

[27] X. Li and Y. Huang, “Applications of residual neural networks in medical imaging,” Medical Image Analysis, 2025.

[28] M. K. Bohmrah and H. Kaur, “Advanced hybridization and optimization of dnns for medical imaging: A survey on disease detection techniques,” Artificial Intelligence Review, vol. 58, no. 4, p. 122, 2025.

[29] A. UrRehman et al., “Attention mechanisms in deep neural networks: principles and applications,” Artificial Intelligence Review, 2024.

[30] M. Guo et al., “Attention mechanisms in deep learning: A survey,” Neural Networks, 2022.

[31] Y. Xie et al., “Transformer based attention mechanisms in computer vision,” IEEE Transactions on Pattern Analysis and Machine Intelligence, 2023.

[32] H. Shah and J. Tembhurne, “Attention mechanisms in convolutional neural networks: a comprehensive review,” Artificial Intelligence Review, 2023.

[33] N. Chibuike and X. Yang, “Transformer-based attention mechanisms for medical image analysis,” Computers in Biology and Medicine, 2023.

[34] S. Woo, J. Park, J.-Y. Lee, and I. S. Kweon, “Cbam: Convolutional block attention module,” in Proceedings of the European Conference on Computer Vision, 2018.

[35] M. Yin, Z. Chen, and C. Zhang, “A cnn-transformer network combining cbam for change detection in high-resolution remote sensing images,” Remote Sensing, vol. 15, no. 9, p. 2406, 2023.

[36] M. Chung, J. B. Won, G. Kim, Y. Kim, and U. Ozbulak, “Evaluating visual explanations of attention maps for transformer-based medical imaging,” in International Conference on Medical Image Computing and Computer-Assisted Intervention, Springer, 2024, pp. 110–120.

[37] Y. Brima and M. Atemkeng, “Saliency-driven explainable deep learning in medical imaging: bridging visual explainability and statistical quantitative analysis,” BioData Mining, vol. 17, no. 1, p. 18, 2024.

[38] A. Rao and O. Aalami, “Towards improving the visual explainability of artificial intelligence in the clinical setting,” BMC Digital Health, vol. 1, p. 23, 2023.

[39] X. Jia et al., “Automatic fracture detection using deep convolutional neural networks,” Medical Image Analysis, 2022.

[40] J. Wu et al., “Deep learning for rib fracture detection on chest radiographs,” Radiology, 2023.

[41] H. Wang, J. Ying, J. Liu, T. Yu, and D. Huang, “Harnessing ResNet50 and SENet for enhanced ankle fracture identification,” BMC Musculoskeletal Disorders, vol. 25, no. 1, p. 250, 2024.

[42] A. Tahir et al., “Ensemble deep learning models for bone fracture detection in x-ray images,” Computers in Biology and Medicine, 2024.

[43] H. Chien et al., “Yolov8-am: Attention enhanced object detection for pediatric wrist fracture,” IEEE Access, 2024.

[44] C. Shorten and T. M. Khoshgoftaar, “A survey on image data augmentation for deep learning,” Journal of Big Data, vol. 6, no. 1, p. 60, 2019.

[45] K. Zuiderveld, “Contrast limited adaptive histogram equalization,” in Graphics Gems IV, P. Heckbert, Ed. Academic Press, 1994, pp. 474–485.

[46] K. He, X. Zhang, S. Ren, and J. Sun, “Deep residual learning for image recognition,” in Proceedings of the IEEE Conference on Computer Vision and Pattern Recognition, 2016, pp. 770–778.

[47] M. Sumon et al., “Attention based cnn architectures for multi-region fracture detection,” Computers in Biology and Medicine, 2025.

